# Genomic-Informed Risk Stratification in T-Cell Lymphoma: Methodological Lessons from an Exploratory Analysis

**DOI:** 10.64898/2026.12.10.26370159

**Authors:** Tony Zbysinski, Nazmul Islam, Bradley Haverkos

## Abstract

**Background:** Clinical prognostic indices such as the International Prognostic Index (IPI) and the Prognostic Index for T-cell lymphoma (PIT) discriminate poorly in peripheral T-cell lymphoma (PTCL), and subtype-specific models are limited by small samples.

**Methods:** We reanalyzed a publicly available PTCL cohort from cBioPortal, restricted to 65 prospectively enrolled patients with MSK-IMPACT sequencing at diagnosis. Clinical and genomic features were screened with univariable Cox regression (*P* < .20) and entered into a subtype-adjusted, ridge-penalized Cox model with 1,000 fractional random-weight bootstrap replicates. Alterations whose 80% CI excluded 1 were labeled adverse or favorable, and a simple rule assigned patients to Favorable, Intermediate, or Adverse groups. Missing IPI and PIT inputs were imputed with a Super Learner–based approach.

**Results:** TP53 (HR, 1.72; 80% CI, 1.33-2.08) and TET3 alterations were adverse, and no favorable alterations were identified. Ten patients were classified as Adverse (median progression-free survival [PFS], 5.20 months) and 55 as Intermediate (35.40 months; log-rank P < .001). Neither IPI nor PIT separated PFS (*P* = .24 and .86).

**Conclusions:** Interpretable, subtype-agnostic genomic risk stratification is feasible in PTCL. This exploratory analysis, derived and evaluated in the same cohort, is intended as a replicable methods template and requires external validation in larger cohorts.

## Introduction

T-cell lymphomas make up roughly 10% to 15% of non-Hodgkin lymphoma (NHL)^1^. With about 79,000 new U.S. NHL diagnoses projected for 2026, there are estimated tens of thousands of T-cell lymphoma cases a year, spread across numerous subtypes of T-cell lymphoma^2,3^. The International Prognostic Index (IPI) and the Prognostic Index for T-cell lymphoma (PIT) were built decades ago from clinical variables alone^4,5^, and both discriminate poorly within individual subtypes. In a pooled analysis of 603 patients with nodal PTCL, c-statistics for overall survival were below 0.70 for both indices in every subtype, and neither was useful for stratifying Angioimmunoblastic T-cell lymphoma (AITL)^6^. In the Johnson et al. analysis AITL was the most frequent subtype and higher IPI and PIT scores were associated with inferior progression-free survival (PFS) on univariable analyses but lost significance on multivariable analyses^7^. Molecular features, as studied here, may supply the prognostic specificity these clinical indices lack. Other work has shown that gene expression profiling split peripheral T-cell lymphoma, not otherwise specified (PTCL-NOS) into GATA3 and TBX21 subgroups with different survival, and reclassified 37% of morphologically diagnosed PTCL-NOS cases into other entities^8^. Such work is promising, but modeling within subtypes shrinks already small development sets. A recent AITL-specific score, for example, had a stronger international prospective cohort size of 282 but is limited to only the AITL subtype^9^.

Johnson et al. have made publicly available a relatively large PTCL dataset, a cohort treated with curative-intent chemotherapy and sequenced on a clinically validated panel^7,10^. It contains 132 patients with 102 progressions with numerous features of potential clinical relevance. AITL (n = 62) and PTCL-NOS (n = 36) make up most of the cohort, alongside other notable subtypes cases of nodal T-follicular helper (TFH; n = 9), ALK-negative (n = 15) and ALK-positive (n = 6) anaplastic large cell lymphoma (ALCL), and monomorphic epitheliotropic intestinal T-cell lymphoma (MEITL; n = 4). Split by these subtypes, the largest analysis set is 62 patients with 50 progressions^11^. Among these subtypes are a different set of three distinctions that have heterogeneous risk profiles. WHO classifications group AITL and nodal PTCL-TFH within one nodal TFH-cell lymphoma family^2^. ALK-positive ALCL is a young, chemotherapy-curable, favorable subtype. Lastly, MEITL is a primary intestinal entity carried over from the source cohort and it does not align with typical nodal framing.

The present publicly available data also shows that even at a more summarized level of “genomic alteration” per gene (any alteration), TET2 is altered in about half of patients, and RHOA, DNMT3A, TP53, and IDH2 are altered in roughly 10% to 30% of patients^7^. A sizable number of genomic alterations only have 2 to 5 patients per alteration, which make them impossible to model. These constraints for such a rare disease would support a subtype-agnostic genomic risk stratification approach when possible. Thus, the objective of the present work was to provide a methods illustration for others to replicate, not definitive results for comparison. This was to explore an interpretable, subtype-agnostic risk stratification framework for PFS in PTCL.

## Methods and Results

This study used publicly available deidentified data and thus additional ethics oversight was not required. For the purposes of our re-analysis and focus on the risk stratification objectives, we omit descriptive summaries and most survival visualizations. In our analysis we restricted the cohort only to those patients who were part of the prospective cohort and who had MSK-IMPACT sequencing on diagnostic biopsy (n = 65) to address concerns of selection bias. We also filtered to genomic alteration features with greater than three instances, in consideration of data sparsity. We began primary analyses with feature screening. Potential clinical and genomic alteration features to include in multivariable modeling were screened with univariable Cox regression, retaining features with a p < 0.20. TP53 alteration carried a consistent effect direction with the authors’ original manuscript (HR 5.46, 95% CI 2.00-14.87).

Other genomic alterations indicated a favorable, albeit nonsignificant, outcome, such as RHOA (HR 0.73, 95% CI 0.36-1.48) and DNMT3A (HR 0.56, 95% CI 0.24-1.31).

For our primary analysis, we repeated the univariable Cox regression screening but with different p-value thresholds of 0.05 and 0.01 to create alternative-strength sets of progression-important genomic alteration features. We then leveraged ridge-penalized multivariable Cox regression, coupled with 1,000 fractional random-weight bootstrapping as a way of acquiring 95% and 80% confidence intervals^11^. The penalty for ridge-penalized Cox regression was selected via 10-fold cross-validation. Univariable Cox regression screened sets contained 9, 4, and 3 terms at the p-value thresholds of 0.20, 0.05, and 0.01 respectively. These sets were used as the basis for each multivariable regression model while also adjusting for subtype of PTCL. Consolidative autologous stem cell transplantation (ASCT) in first remission was excluded from multivariable modeling, as it represents a post-baseline event contingent on survival to transplant, and its inclusion as a time-zero variable would introduce immortal time bias by crediting event-free survival time prior to transplant to the ASCT-exposed group.

Transplant date was not available in the dataset to support a time-dependent covariate, precluding a bias-corrected assessment of ASCT’s independent effect within this model. For the purposes of our methods illustration, we present results using the p-value threshold 0.20 set of terms from univariable Cox regression. Additionally, we leverage more relaxed 80% confidence intervals for the purposes of risk stratification. In the p < 0.20 feature set multivariable model, prognostically important features were determined to be: age over 75, presence of extranodal disease, greater than 10% of genome alteration, male sex, and genomic alterations of DNMT3A, TET3, TP53, and co-occurrence of both TP53 and TET2. Specifically, TP53 in our reduced-cohort analysis had the strongest adverse signal (HR 1.72, 80% CI 1.33-2.08).

In order to apply interpretable risk stratification, genomic alteration features were labeled adverse or favorable by the direction of the multivariable HR and by whether the corresponding 80% CI bound excluded a value of 1, inspired by other cancer risk stratification studies^12–14^.

Patients were assigned to Favorable, Adverse, or Intermediate categories according to a system of simple logic. If a given patient had any Favorable feature in the absence of any Adverse features, they were risk classified as having a favorable PFS outcome. The same logic was applied for Adverse features. If a given patient had both Adverse and Favorable features, or neither, they were simply classified into the Intermediate category. A more stringent version of this logic could be applied to elucidate more impactful PFS risk stratification features where HR and 80% CI bounds of 1.10 and 0.90 can be used instead. 80% bounds were deliberately selected to be lenient and more encompassing. The logic for risk stratification was ultimately simple by design so that a clinician can reconstruct the assignment based on a set of individual features alone. For sake of brevity we report only the p < 0.20 feature set that was included in multivariable modeling, which revealed 2 adverse genomic alteration features, TET3 and TP53, and no favorable features using the 80% CI bounds excluding a value of 1.

Applied to this defined cohort, the risk stratification logic produced 55 intermediate and 10 adverse classified patients, with median PFS of approximately 35.40 and 5.20 months respectively. In order to compare this genomic-only driven risk stratification method to another default risk stratification method, we sought to compare the risk stratification to both IPI and PIT. The publicly available clinical data did not have complete data necessary for IPI and PIT for all patients, therefore, we employed a Super Learner-based single imputation method^15^ to impute dehydrogenase, missing necessary inputs for IPI and PIT. The most notable missing inputs were lactate which was missing in 35 patients, and bone marrow involvement, used in PIT, which was missing in 21 patients. Imputation performance, measured by mean cross-validated AUC, was high for both lactate dehydrogenase and bone marrow involvement. When stratifying patients by IPI and PIT, results indicated that neither separated PFS well (log-rank p = 0.24 and p = 0.86 respectively). Figure 2 visualizes, via a Sankey diagram, the migration of patients from groupings of PIT score to the simple genomic risk stratification, where even some lower PIT-scored patients (0-1) were stratified into a strongly adverse category.

**Figure 1.**
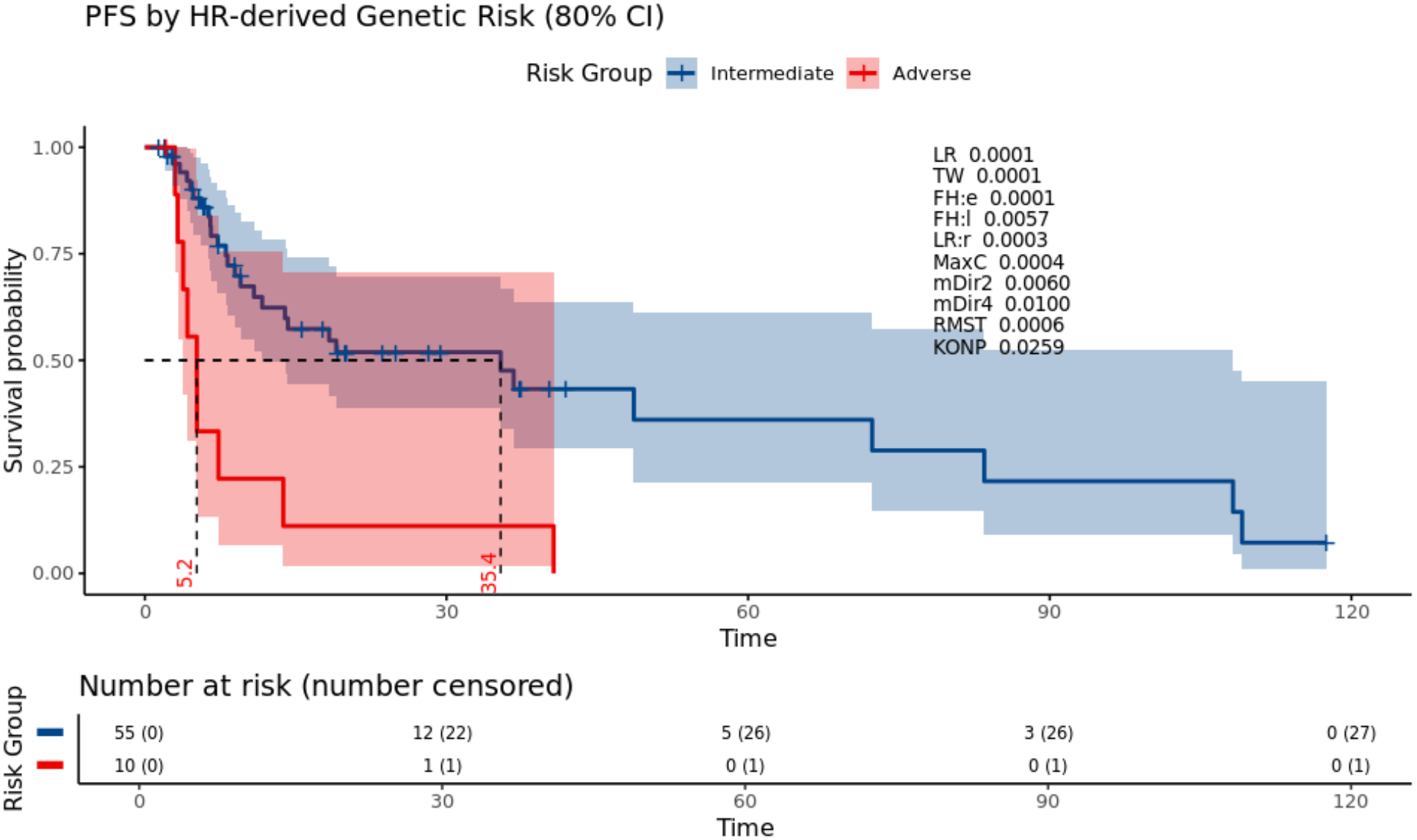
Progression free survival (PFS) in a 65-patient PTCL cohort by genomic-driven risk stratification logic. Genomic alteration features were selected using 80% CI from fractional random weight bootstrapping of a ridge-penalized multivariable Cox regression model. Survival curve significance tests were Log-rank (LR), Tarone–Ware (TW), Fleming–Harrington with early/late weighting, Max-Combo, mdir weighted LR, KONP, and RMST tests. Tests like TW, FH, mdir, and Max-Combo are sensitive to gradually diverging or delayed effects, whereas Renyi/KONP/RMST address crossing or non-proportional hazards. *Abbreviations*: Hazard Ratio (HR).

**Figure 2.**
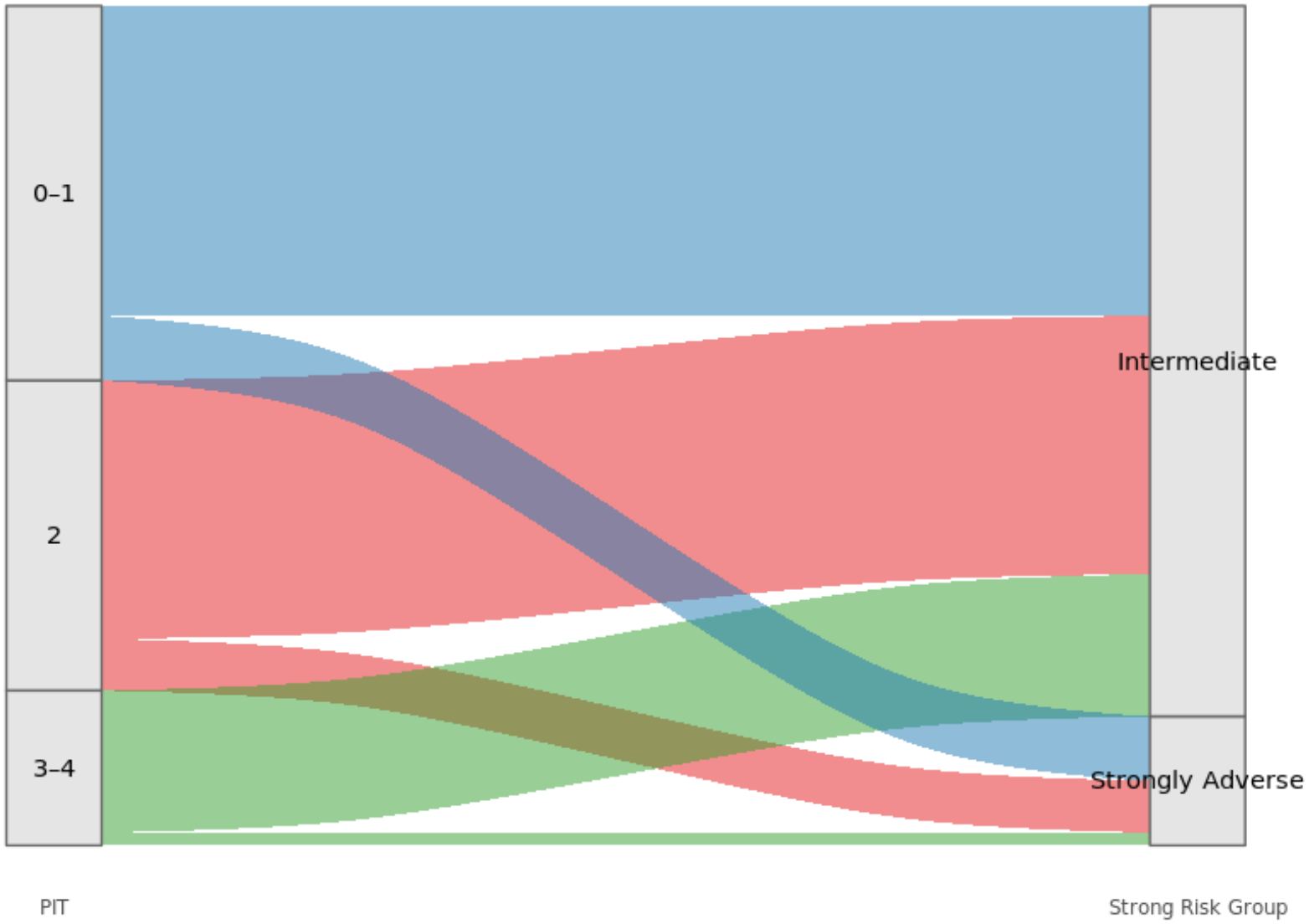
Sankey diagram depicting migration of 65 PTCL patients from Prognostic Index for T-cell lymphoma (PIT) risk groupings to the simple genomic-driven risk stratifications. Genomic alteration features driving risk stratification logic were selected using 80% CI from fractional random weight bootstrapping of a ridge-penalized multivariable Cox regression model.

## Discussion

In our analysis, the simplified genomic-driven approach captured subtype-specific risk in two broader categories and identified other driving alterations, without the sample size lost to a subtype-stratified analysis. The next step is validation in cohorts larger than any single center can offer. Concretely, groups holding PTCL cohorts could (1) test the TP53 and TET3 assignments externally, targeting more progression events^16^; (2) calculate the required sample size before developing any new model^17^; (3) report subtype-adjusted and subtype-stratified estimates side by side; and (4) collect complete IPI and PIT inputs, particularly lactate dehydrogenase and bone marrow involvement, so comparisons with clinical indices no longer depend on imputation.

Our illustrative exposition of a previously described method in PTCL is not without limitations. This analysis used a single center cohort with no external validation. PFS is the only outcome available in this analysis as well, where overall survival or other clinically meaningful endpoints could be, if available, used in parallel to strengthen significant findings. Among our select features for our simple genomic-driven risk stratification logic, we found no “favorable” feature in this cohort, however, we hope that this methods illustration can demonstrate otherwise in future studies. A considerable limitation is that the features selected via univariable screening were, after a series of steps, used to risk stratify patients of the same cohort. This was considered necessary given the small cohort size, and our most important goal was to simply illustrate an alternative risk stratification scheme. Other limitations were that univariable screening was done without multiplicity adjustment, some risk stratifying features relied upon a very small n, and IPI and PIT comparisons were reliant upon imputation-completed data.

This illustrative analysis exists because one group deposited a reasonably well-annotated cohort in a public repository^7,18^. Several such cohorts, deposited with harmonized baseline variables and outcomes, would allow pooled analyses that move PTCL from illustrations like ours toward risk tools that change care in a rare disease with dismal outcomes. We offer this template to institutions and organizations holding larger datasets and ask that they apply and share what is found.

## Data Availability

All data used in this analysis was already publicly available on cBioPortal: https://www.cbioportal.org/study/summary?id=mtnn_msk_2022.

